# Establishment of a patient biorepository to promote phage therapy for pulmonary *M. abscessus* infection

**DOI:** 10.64898/2026.12.23.26371257

**Authors:** Bridget Dowd, Robert Hopkins, Johan Vikstrom, Katheryne Ferrera, Komal Rasal, Thomas Hunt, Waqas Chaudhry

## Abstract

**Background:** Patients with pulmonary *M. abscessus* infections (a chronic, difficult-to-treat infection) have few options for phage therapy-enabling susceptibility testing due to the logistical demands on their physicians.

**Materials and Methods:** Patients self-enrolled in our biorepository, signed an electronic informed consent, and submitted sputum samples from home. Patients also completed an optional monthly symptoms assessment.

**Results:** From October 2025 to September 2026, 37 patients from 16 states self-enrolled, and 27 (73%) returned at least one sputum sample (51 samples total). By comparison, physician referral yielded isolates from 17 patients. Twenty-three biorepository participants completed 58 clinical questionnaires.

**Conclusions:** Establishing early contact with patients infected with *M. abscessus* enabled us to perform phage susceptibility testing, collect baseline data on symptoms and quality of life, and identify prospective patients and sites for expanded access treatment and clinical trials.

## Introduction

Difficult-to-treat infections are those that have failed to respond to prior antimicrobial therapy. Among these are antibiotic-resistant infections, which are projected to cause 39.1 million deaths between 2025 and 2050.^1^ These infections may be one of the most pressing modern problems among patients with chronic bronchiectasis and require innovative solutions.

*Mycobacterium abscessus* is a nontuberculous mycobacterium (NTM) that causes opportunistic lung infections in people with structural lung disease, such as cystic fibrosis (CF) and bronchiectasis, lung transplant recipients^2^, and older adults.^3^ In a cohort of Medicare beneficiaries aged 65 and older, there were 59,724 new cases of NTM pulmonary disease between 2010 and 2019, an average annual incidence of 20.1 per 100,000.^3^ In national Labcorp testing data, *M. abscessus* accounted for roughly 13% of NTM-positive pulmonary specimens.^4^ NTM infections are most common among older adults over 65 and women.^3^ The standard of care requires multiple concomitant antibiotics for months.^2,5^ These antibiotics commonly fail to eradicate the disease^6^, and they are poorly tolerated, often causing ototoxicity, nausea, loss of appetite, and gastrointestinal issues.^7^ NTM infections are also costly. NTM pulmonary disease cost an estimated $815 million in 2010, with medications accounting for 76% of expenditures. ^8^ Because this is a high-burden, high-cost infection, additional economic incentives are needed to support the development of new treatments. The FDA has granted “orphan status” to drugs and therapies for other NTM infections^9^, and we believe that other regulatory incentives are worth consideration. Because of the organism’s intrinsic resistance to conventional treatments, a new approach is needed.

Bacteriophage, a naturally occurring virus that infects and kills bacteria, may represent a promising therapeutic option for patients suffering from difficult-to-treat infections, including chronic lung infections. In 2019, a lung transplant patient received phage therapy for antimicrobial-resistant *M. abscessus*, and the treatment was well tolerated, resulting in *M. abscessus* no longer being able to be isolated from the patient’s sputum or blood.^10^ More recently, a double-blind, randomized, placebo-controlled trial in CF adults with *Pseudomonas aeruginosa* infection found that a nebulized phage cocktail was well tolerated and reduced *P. aeruginosa* levels in sputum compared with the placebo group.^11^ Expanding this approach from an isolated success into something that can reach patients nationwide remains a challenge. Phage therapy clearly represents a promising treatment for patients with difficult-to-treat infections who have exhausted conventional therapies, yet it is not widely available. There is a clear need to make personalized phage therapy widely available through phage susceptibility testing of *M. abscessus* isolates and subsequent manufacturing.

To identify phage for an individual patient, sputum samples must be cultured and tested for phage susceptibility against our phage library. Our research team initially relied on physicians to submit patient isolates. This approach required a long turnaround time before phage susceptibility test results could be made available, as it required physicians and institutions to draft, review, and approve material transfer agreements, informed consent forms, minimal-risk sputum collection protocols, and other documents. Recognizing that this was an obstacle stemming from institutional barriers rather than patient need, we established an IRB-approved biorepository. This allowed prospective participants to learn about a treatment that their physician may not have been aware of. By establishing early contact with prospective patients and performing phage susceptibility testing early, before it is urgently needed, we addressed this barrier.

## Materials and Methods

A biorepository was established for patients with pulmonary *M. abscessus* infection. Patients could enroll and submit sputum samples for bacterial isolation and phage susceptibility testing. Individuals are eligible to participate if they are adults (>18 years of age) living in the United States with a prior history of *M. abscessus* isolated from their sputum. To participate, individuals must be able to provide informed consent and produce sputum.

The study was publicized to prospective patients via word of mouth, LinkedIn outreach, Google Ads, and the Tolka AI Therapeutics mailing list. Prospective participants completed a sign-up form on our website to indicate their interest. Some biorepository participants enrolled because their physician told them about it. After establishing the biorepository, we reached out to many physicians with whom we had previously been in contact but had not received isolates due to their clinical or administrative workloads. Many of these physicians requested that their patients self-enroll without additional physician input.

Following initial registration, participants received an informed consent form via DocuSign. Participants had the option to select “Yes” or “No” for a variety of optional consents, including participation in cough monitoring via a non-invasive smartwatch and permission for Tolka to contact their physician regarding their care. Participants provided their home address and the name and institution of their treating physician.

A sputum collection kit is sent to the patient’s home in an insulated cardboard box. It contains two specimen cups, two biohazard bags, ice packs, IRB-approved sputum collection instructions, de-identified labels, and a prepaid return label. Participants are instructed to collect two morning sputum samples on consecutive days. Participants keep the first day’s sputum sample in their home fridge and ice packs in the home freezer until they are ready to ship it.

De-identified sputum samples arrive at our Miami laboratory and are immediately streaked onto an agar plate in a biosafety cabinet to isolate *M. abscessus*. Once isolated, the lab team confirms that the bacteria is *M. abscessus* using DNA extraction. Liquid *M. abscessus* cultures are banked at −80 °C.

Once *M. abscessus* is confirmed, the isolate gets tested against our large and diverse phage library. If a suitable phage is identified, the Tolka team can reach out to the treating physician to confirm interest in treatment under a single-patient-access IND.

Patients are also asked to complete an optional monthly Quality of Life Questionnaire and its NTM module. (QOL-B, v3.1) This is a self-administered questionnaire with eight domains, including Respiratory Symptoms, Physical, Role, Emotional and Social Functioning, Vitality, Health Perceptions, and Treatment Burden. The QOL-B was developed and validated in adults with NCFB (non-cystic fibrosis bronchiectasis).^12^ We paired this with an NTM module, which addresses 4 additional domains — NTM Symptoms, Body Image, Digestive Symptoms, and Eating Problems — and was validated in patients with MAC (*M. avium* complex), a different NTM species.^13,14^ Each scale and domain was scored separately on a 0–100 scale, with higher scores indicating fewer symptoms and better functioning, and no total score was calculated.^12,14^

Claude (Claude Opus 5.5; Anthropic, San Francisco, CA) was used in the preparation of this work. It was used to write analysis code that produced the descriptive statistics here and to generate the figures. All values were checked by the authors, and all figures were checked for accuracy before inclusion. Claude was also used to assist with the literature review, the compilation of relevant sources, and the formatting of references. All content was reviewed, edited, and verified by the authors. The authors take full responsibility for the content and accuracy of this article.

## Results

The study was reviewed by BRANY IRB (Study #25-08-468-1945) and was approved on 24 October 2025.

We compared patient enrollment using two approaches: physician-submitted isolates and biorepository signups. Physician-submitted isolates accounted for 17 enrolled participants from November 2024 to May 2026. From October 2025 to September 2026, 37 participants enrolled in the biorepository and signed an informed consent form. (**Figure 1**) Twenty-seven (73%) biorepository participants returned at least one sputum sample. Many patients mailed two or more samples to our laboratory, resulting in a total of 51 samples received through the biorepository enrollment pathway. We found that patient self-enrollment is a more effective strategy for patient recruitment than working with physicians to collect bacterial isolates required for phage susceptibility testing.

**Figure 1.**
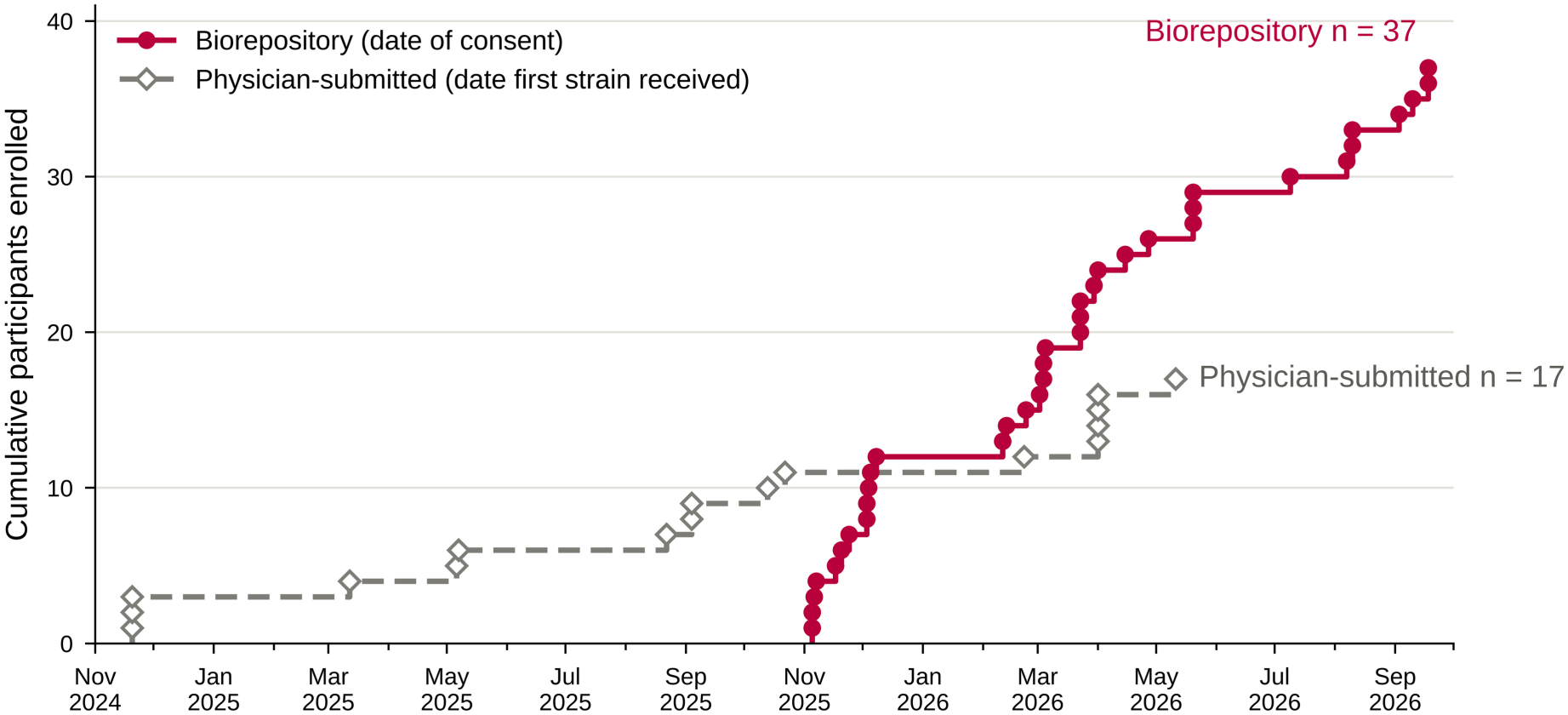
Cumulative enrollment by recruitment pathway, November 2024 to September 2026. Cumulative count of participants enrolled through the patient-facing biorepository (dated by consent) and through physician-submitted isolates (dated by receipt of the first strain). Biorepository n = 37; physician-submitted n = 17. Data cutoff: 20 September 2026.

Of 75 isolates from the biorepository participants and physician-submitted samples, 39 were subspecies *abscessus* (52%), 16 were subspecies *massiliense* (21%), and 8 were subspecies *bolletii* (11%). Eight isolates had no NTM growth (11%), and 4 were identified as a species other than *M. abscessus* (5%). Colony morphology was available for 59 isolates. Thirty-seven were rough (63%), 20 were smooth (34%), and 2 showed both rough and smooth morphotypes (3%). (**Figure 2**)

**Figure 2.**
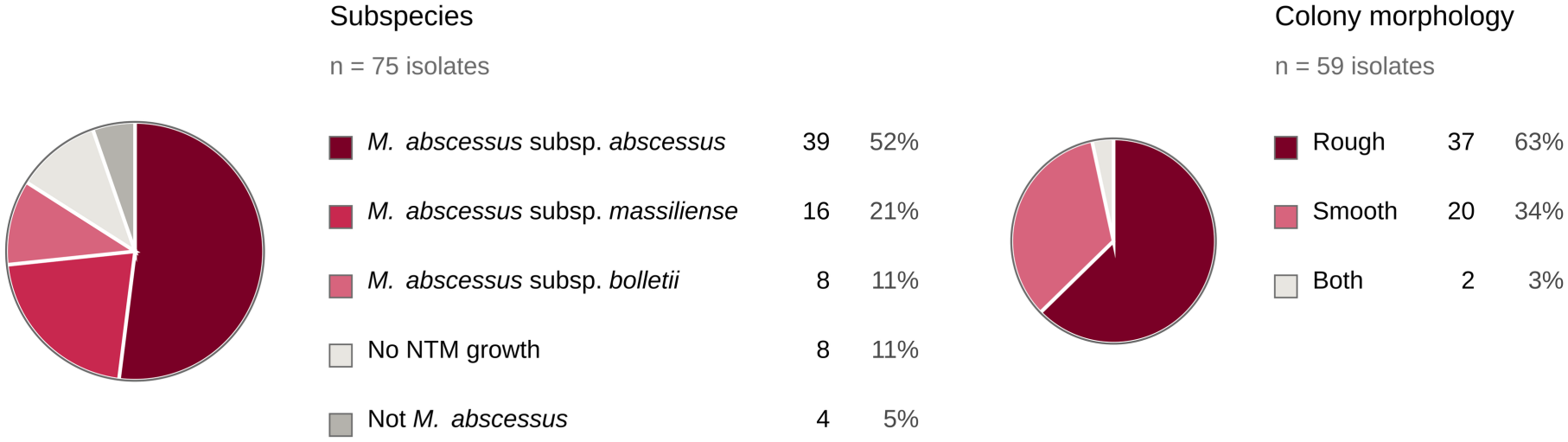
Subspecies identification and colony morphology of submitted isolates from the patient biorepository and physician submission pathways. Left: subspecies of all isolates received through both recruitment pathways (n = 75). Right: colony morphology for isolates with morphology documented (n = 59). NTM, nontuberculous mycobacteria. Data cutoff: 20 September 2026.

This biorepository has expanded Tolka’s efforts into a nationwide effort. We have enrolled patients from 16 different U.S. states (**Figure 3**). Because many patients checked the optional consent for Tolka to contact their treating physicians, we have also been able to grow our physician network as well. Tolka is now collaborating with 37 physicians across 20 institutions in 13 U.S. states. This has allowed us to increase awareness of phage therapy for *M. abscessus* among pulmonologists and infectious disease physicians across the country.

**Figure 3.**
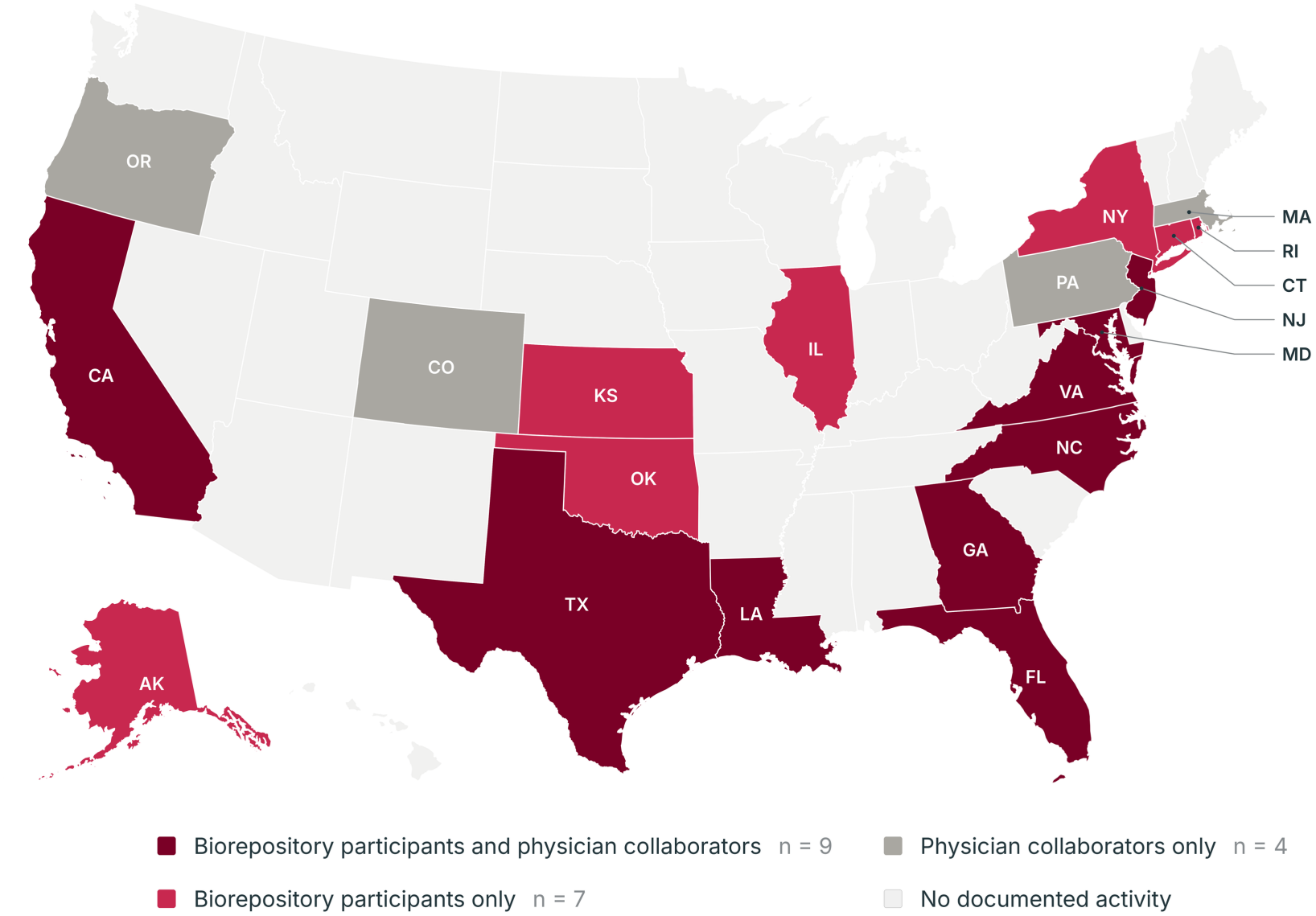
Geographic distribution of the biorepository and physician network. United States map showing states with biorepository participants, physician collaborators, or both. Biorepository participants and physician collaborators, n = 9 states; biorepository participants only, n = 7 states; physician collaborators only, n = 4 states. Participants were enrolled from 16 states, and collaborating physicians practiced in 13 states, across 20 states in total. Data cutoff: 20 September 2026.

We collected clinically relevant data regarding the patients’ health using the Quality of Life Bronchiectasis Questionnaire and its NTM module (**Figure 4**). We invited participants to complete it monthly to track baseline quality of life, symptoms, and treatment burden. Twenty-three of 37 consented biorepository participants (62%) completed it at least once, contributing 58 questionnaires. (**Figure 5**) Fifteen (65%) responders completed two or more assessments, and 11 (48%) completed three or more. (**Figure 6**) The median age of participants was 66 years, and 78% were female.

**Figure 4.**
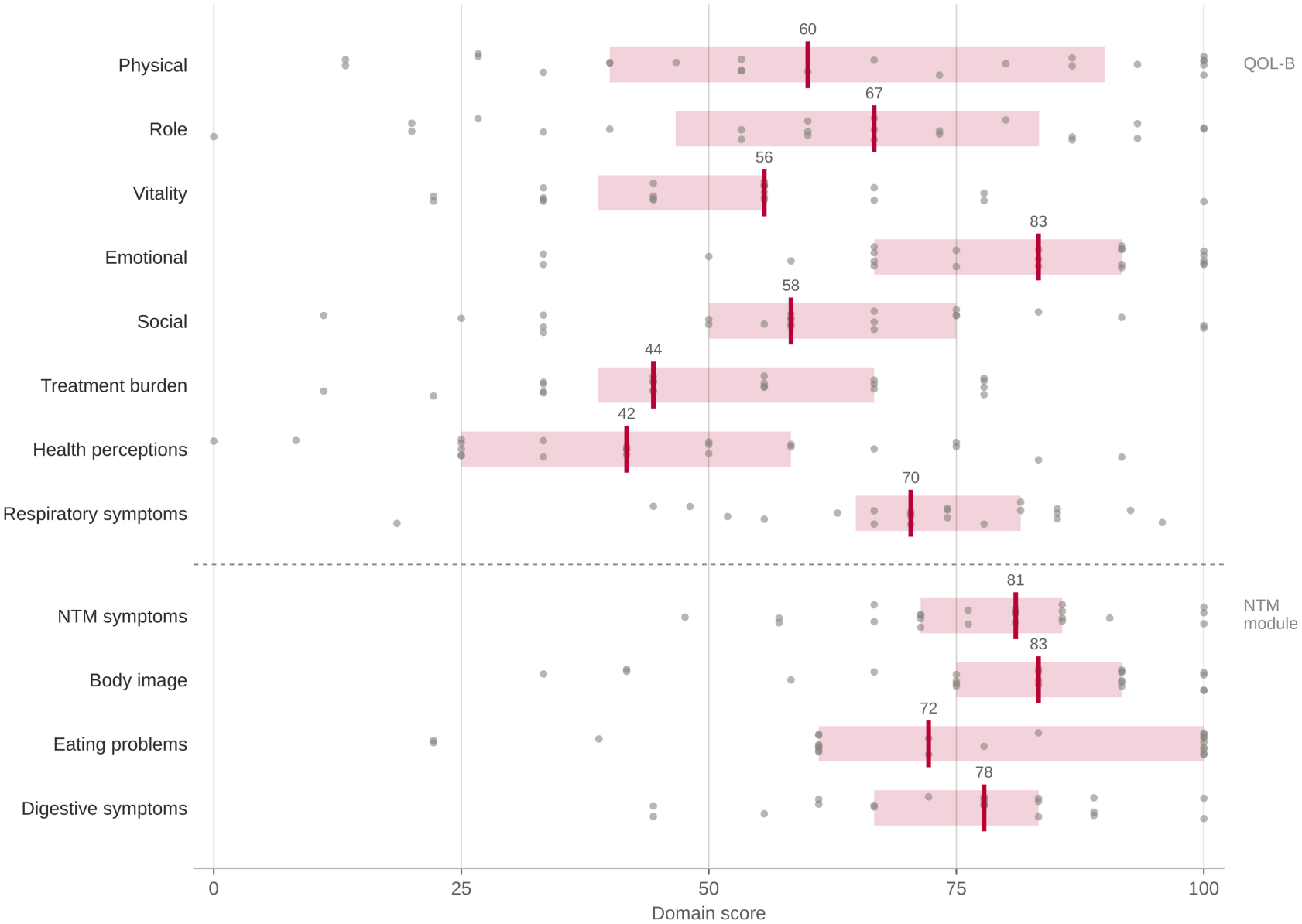
QOL-B and NTM module domain scores at the first questionnaire. Domain scores for the first questionnaire completed by each participant (n = 23). Scores range from 0 to 100, with higher scores indicating fewer symptoms and better functioning. Dots are individual participants, the shaded bar is the interquartile range, and the vertical line is the median. QOL-B v3.1 domains were scored per the published key, and NTM module domains per Henkle et al. No total score was calculated. Data cutoff: 20 September 2026. QOL-B, Quality of Life Questionnaire-Bronchiectasis; NTM, nontuberculous mycobacteria.

**Figure 5.**
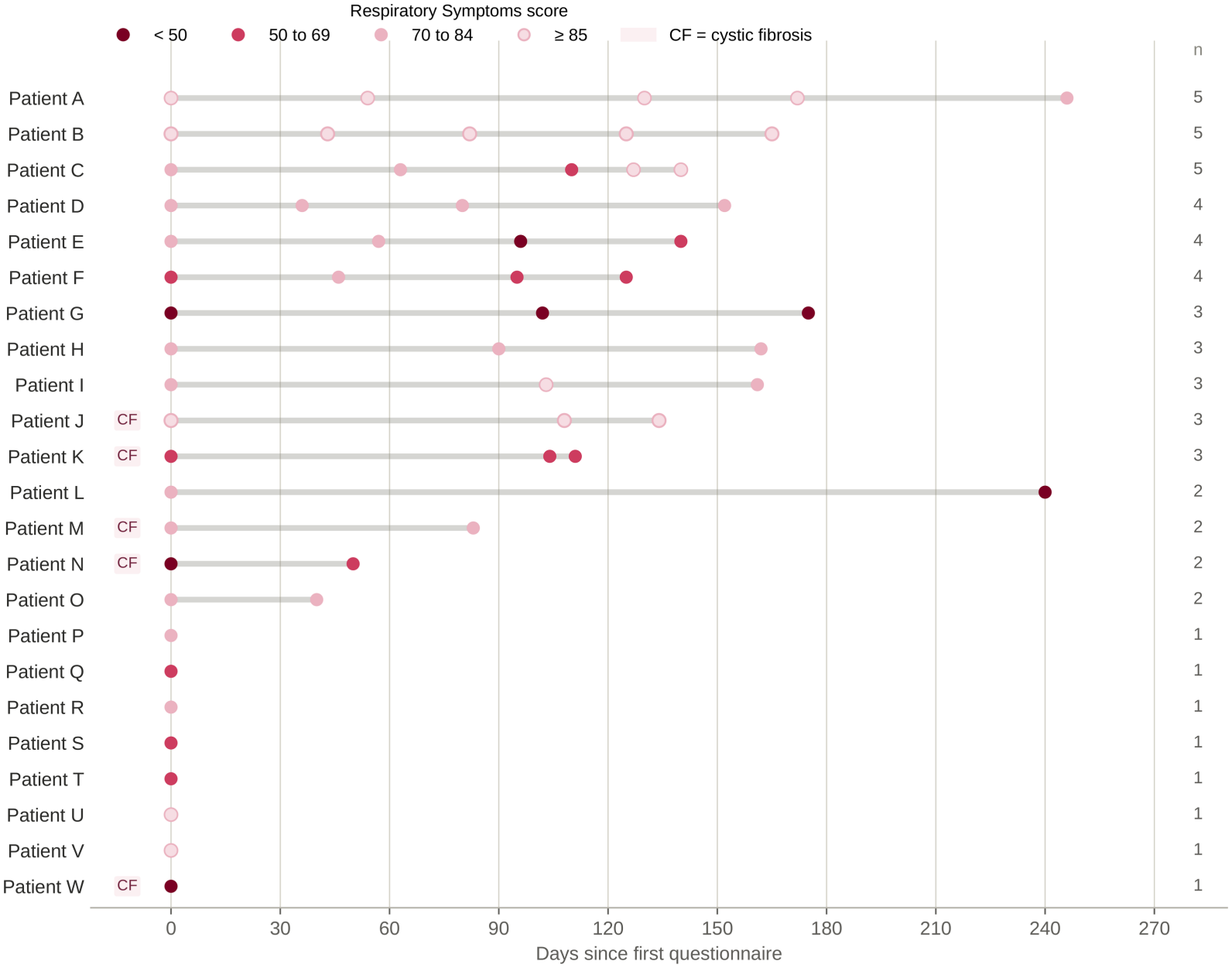
Patient’s Respiratory Symptoms score over time. The Respiratory Symptoms domain is part of the QOL-B module and is scored from 0 to 100, with 100 indicating the absence of respiratory symptoms in the past week. Each row represents one participant, ordered by the number of questionnaires completed and then by the length of follow-up. Of 37 consented participants, 23 (62%) completed at least one questionnaire, contributing 58 questionnaires in total; 15 completed two or more, and 11 completed three or more. The median interval between questionnaires was 49 days (IQR 39 to 74). CF, cystic fibrosis.

**Figure 6.**
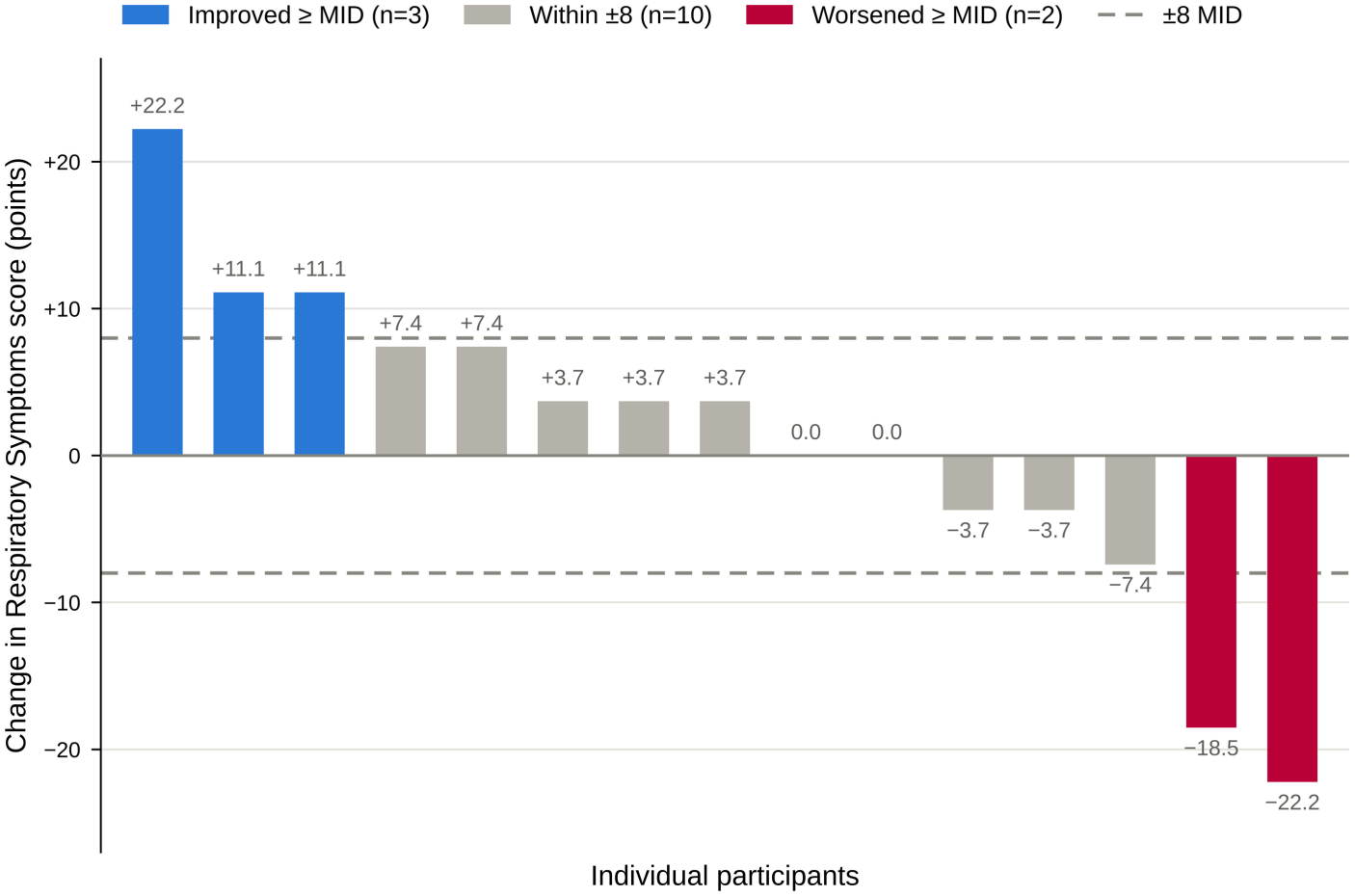
Change in QOL-B Respiratory Symptoms score from the first to the last questionnaire of participants with two or more questionnaires (n = 15). Each bar represents one participant. Dashed lines mark the minimal important difference (MID) of ±8 points.

Of the 22 participants who reported a diagnosis, 17 (77%) had NCFB (non-CF bronchiectasis), and 5 (23%) had CF. Patients with *M. abscessus* reported a significant treatment burden. The QOL-B assessment and its NTM module are divided into “domains”. One of these domains is “treatment burden,” scored on a scale of 0 to 100, with 100 indicating a better quality of life.^12^ Forty-eight percent of participants reported that side effects from NTM medications bothered them a lot or moderately, highlighting the burden of treatment in this population. In general, domain scores trended higher for the NCFB group vs. the CF group except for treatment burden and eating problems. (**Figure 7**)

**Figure 7.**
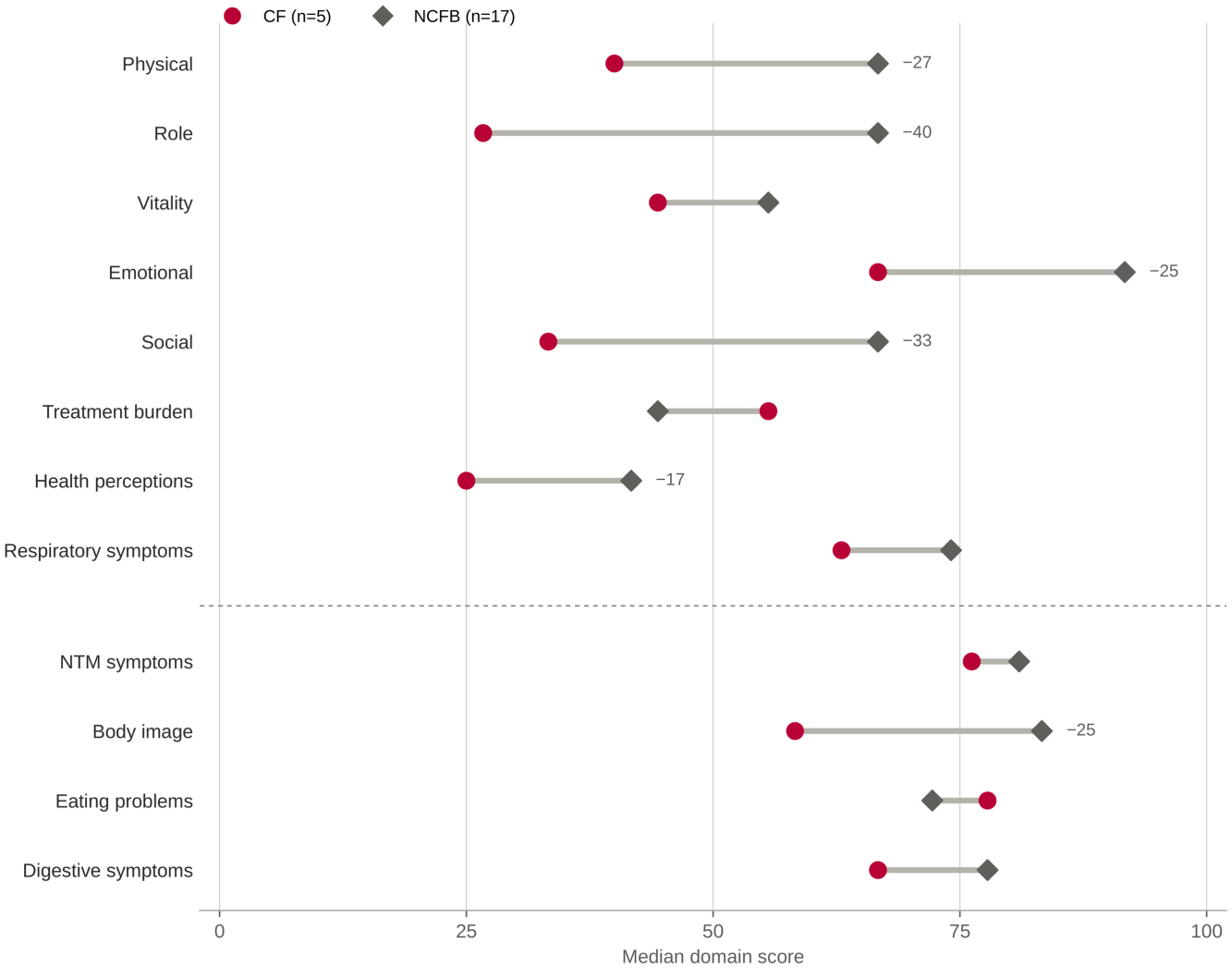
Domain scores at the first questionnaire by underlying diagnosis. Median domain scores for participants with cystic fibrosis (n = 5) and non-CF bronchiectasis (n = 17). One participant without a recorded diagnosis was excluded. Labels show the CF minus NCFB difference where that difference was 15 points or greater. Scores range from 0 to 100, with higher scores indicating better status. CF, cystic fibrosis; NCFB, non-CF bronchiectasis.

Twenty participants (91%) reported a diagnosis of nodular disease on prior CT scans. Seven participants (32%) reported cavitary disease on prior CT scans. Eight of 20 participants (40%) reported current antibiotic use for their condition, and 18 of 20 (90%) reported prior antibiotic courses. Of the 20 patients who self-reported their current antibiotics, 12 (60%) were on no antibiotics, 2 (10%) were on 1 antibiotic, 3 (15%) were on 3 antibiotics, and 3 (15%) were on more than 3 antibiotics. Daytime cough and sputum production were reported by 21 of 23 participants (91%). Patients commonly reported daytime cough, coughing up mucus, shortness of breath with activity, and difficulty sleeping (**Figure 8**)

**Figure 8.**
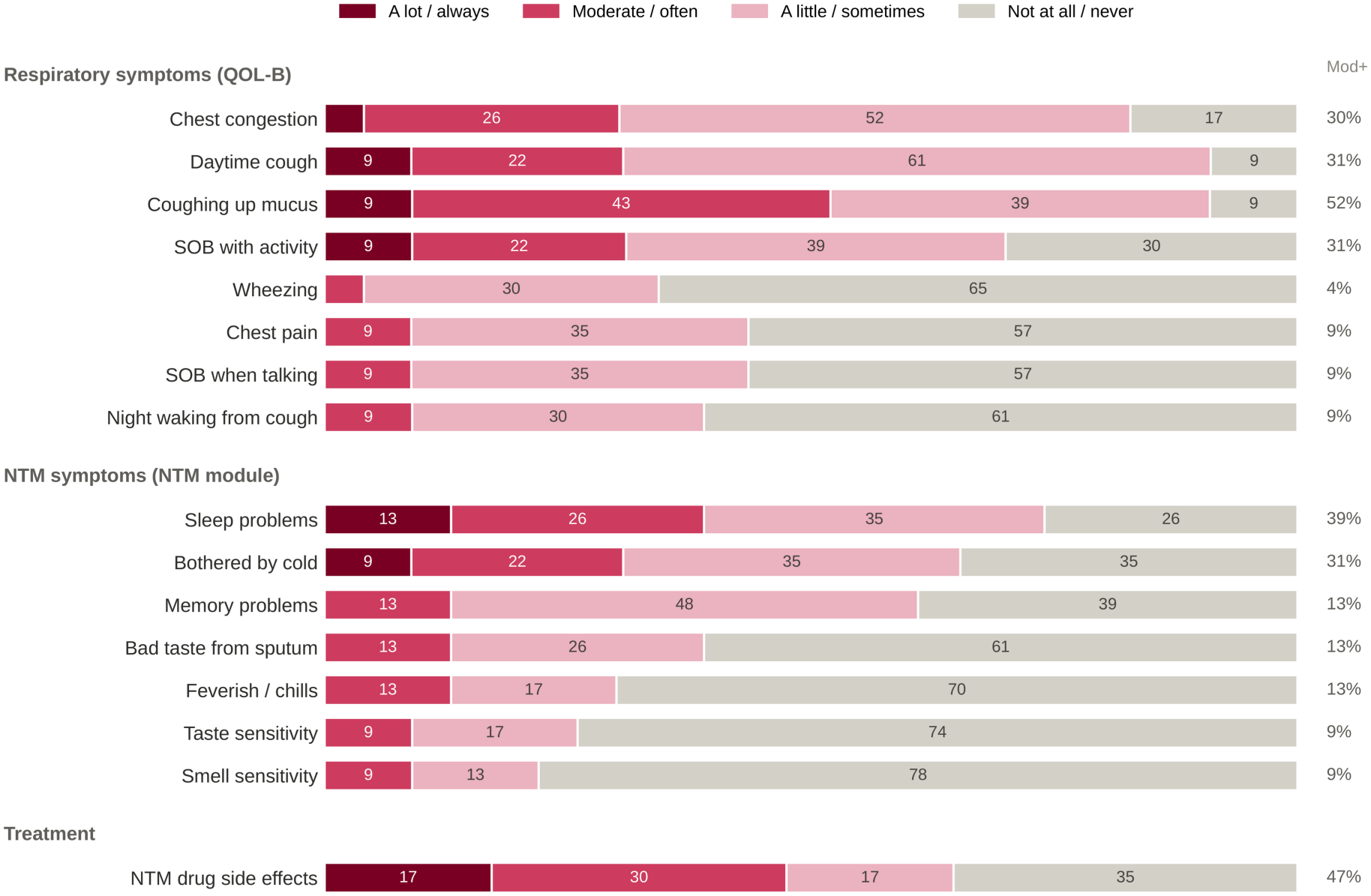
Respiratory and NTM symptom burden at the first questionnaire. Item-level responses for participants completing a first questionnaire (n = 23), shown as the percentage of participants at each response level. The right-hand column gives the percentage reporting moderate or worse. Responses are grouped by severity. Items shown are 29 to 31 and 33 to 37 from the QOL-B Respiratory Symptoms domain, together with the NTM symptom items and item 38 from the NTM module. Item 32 (sputum color) is not shown.

## Discussion

Establishing a patient biorepository has enabled us to connect more patients with phage susceptibility testing and to gather useful clinical data on patients with *M. abscessus*. This project has “laid the groundwork” for recruiting patients for future clinical trials and potential future commercialization. By making early contact with the affected patient population with rare but difficult-to-treat infections, we have gained a head start on testing patient isolates against our phage library, establishing relationships with patients’ treating physicians, collecting baseline QOL-B data, developing potential expanded-access plans, and defining clinical trial entry criteria and endpoints. This represents an important step forward in making phage therapy more accessible to patients suffering from antibiotic-resistant infections.

By obtaining isolates in-house before treatment is planned, we can complete preliminary phage susceptibility testing for patients long before treatment is urgently needed. This approach allows ample time for phage susceptibility testing and manufacturing for personalized phage. These results highlight the need for early patient enrollment and recruitment, particularly for difficult-to-treat infections that have failed previous therapies. The biorepository also provides a model for other rare infections that demand personalized therapies at scale.

Tolka’s biorepository has expanded Tolka’s efforts into twenty states, broadening our network of patients, physicians, and collaborators. Many patients travel out of state to major academic institutions for NTM care. This biorepository has allowed us to identify institutions that may serve as clinical trial sites where many potential participants already receive NTM care.

Obtaining baseline QOL-B data from patients with *M. abscessus* supports clinical trial testing. QOL-B scores track clinical changes in quality-of-life parameters.^12^ Quittner reports that a change of 8 points in the Respiratory Symptoms domain is the minimal important difference (MID), the smallest change patients perceive as meaningful.^12^ Collecting data on patients’ QOL-B scores at baseline allows us to compare with post-treatment scores in single-patient expanded access cases and generate exploratory differences that can be tested as clinical trial endpoints. This is an important step in gathering data to determine whether phage therapy may improve the quality of life for these patients.

This study has several limitations. The sample size is small, and all analyses were descriptive, which limits the generalizability of these data. The comparison between the two enrollment pathways, biorepository and physician-referral, was conducted over different time periods. Physician referral was our main method of patient recruitment from November 2024 to October 2025, and the biorepository was our main method of recruitment from October 2025 to September 2026. Therefore, differences between these two methods may be due to factors other than the method itself. Finally, the QOL-B was validated in adults with non-CF bronchiectasis, excluding people with CF^12^, and the NTM Module in patients with *M. avium* complex pulmonary disease^14^; neither instrument has been validated in CF or in *M. abscessus* pulmonary disease, so these results should be interpreted in this context.^14^

Phage therapy may be a promising treatment for patients with difficult-to-treat infections, yet access to phage susceptibility testing is currently limited by institutional barriers, including the need for material transfer agreements, contracts, and confidentiality agreements. Establishing an IRB-approved patient biorepository allows patients who have exhausted conventional treatment options to access phage susceptibility testing for their isolate. The Tolka AI Therapeutics biorepository, therefore, is a first step toward democratizing access to and the successful commercialization of phage therapy for a wider number of patients. Performance of phage susceptibility testing in this cohort is ongoing and will be reported separately.

## Acknowledgements

The authors would like to thank all of the physicians with whom we have collaborated.

Generative AI (Claude Opus 5.5; Anthropic, San Francisco, CA) was used as described in the Materials and Methods. No writing or editing assistance was received from a third-party organization. The manuscript was submitted by an author.

## Author Contributions

Bridget Dowd: Data curation; Formal analysis; Investigation; Methodology; Project administration; Visualization; Writing – original draft. Robert Hopkins: Conceptualization; Investigation; Project administration; Supervision; Writing – review & editing. Johan Vikstrom: Conceptualization; Funding acquisition; Supervision; Writing – review & editing. Katheryne Ferrera: Investigation; Project administration. Komal Rasal: Investigation; Project administration. Thomas Hunt: Investigation; Project administration. Waqas Chaudhry: Investigation; Supervision; Writing – review & editing.

## Statements and Declarations

### Ethical considerations

This study was reviewed and approved by the Biomedical Research Alliance of New York (BRANY) Institutional Review Board (Study #25-08-468-1945) on 24 October 2025.

### Consent to participate

All participants provided written informed consent electronically via DocuSign prior to enrollment. Participants separately indicated consent or refusal for each optional study element.

### Consent for publication

Not applicable. No individual participant details, images, or videos are included in this article; all data are reported in aggregate.

### Declaration of conflicting interest

All authors are employees of Tolka.ai, Inc., doing business as Tolka AI Therapeutics, which is developing bacteriophage therapies for *Mycobacterium abscessus* infections.

### Funding statement

Collection and characterization of bacterial isolates and development of the phage library were funded in part with Federal funds from the National Institute of Allergy and Infectious Diseases, National Institutes of Health, Department of Health and Human Services, under Contract No. 75N93024C00062. The patient biorepository and all other work were funded by Tolka AI Therapeutics.

### Data Availability Statement

The data supporting the findings of this study are not publicly available. Participants have a rare infection, and the combination of state of residence, age, diagnosis, and treating institution would allow individual participants to be re-identified even from a de-identified dataset. Participants consented to the study team’s use of their data for research but did not consent to the public deposition of their data. Aggregate data are reported in the article and its figures. Reasonable requests for additional aggregate or summary data may be directed to the corresponding author.

## Notes

### Author Declarations

Ethics committee/IRB of Biomedical Research Alliance of New York (BRANY) gave ethical approval for this work (Study #25-08-468-1945, approved 24 October 2025).

